# Avoiding the call, checking the screen: exploring the relationship between problematic smartphone use and telephone anxiety

**DOI:** 10.64898/2026.12.07.26368841

**Authors:** Nadine D. Wolf, Mike M. Schmitgen, Robert C. Wolf

## Abstract

The widespread adoption of smartphones has fundamentally reshaped human communication, promoting text-based and asynchronous interaction while diminishing the centrality of voice-based telephone calls. Remarkably, this shift has coincided with growing public attention to telephone anxiety, also termed “telephobia”, defined as marked fear and avoidance of making or receiving phone calls. Despite these developments, little is known about how telephone anxiety relates to problematic smartphone use (PSU) and associated psychological characteristics. In an anonymized online survey, 129 adults (18–65 years) completed questionnaires assessing telephone avoidance, smartphone use patterns, nomophobia, fear of missing out, depressiveness, social anxiety, impulsivity, specific phobias, and personality traits. Based on psychometric classification, participants were categorized as telephobic (n = 70) or non-telephobic (n = 59). Between-group comparisons revealed that telephobic individuals reported significantly higher levels of PSU, depressiveness, social anxiety, impulsivity, neuroticism, and broader phobia symptoms, alongside lower extraversion (p < 0.05, FDR-corrected). Within the telephobic subgroup, telephone avoidance behavior was positively associated with depressiveness, social anxiety, and neuroticism, and negatively associated with extraversion (p < 0.05, FDR-corrected). Mediation analyses indicated an indirect-only association between PSU and telephone anxiety severity via neuroticism. These findings extend research on PSU by linking it to a comparatively understudied form of communication-related avoidance. The observed associations suggest that telephone anxiety and maladaptive smartphone use may partly converge within broader affective and personality-related vulnerability patterns, with neuroticism potentially contributing to their relationship.

## 1. Introduction

The rapid diffusion of smartphones has profoundly altered patterns of human communication. Voice based telephone calls, once the “default mode” of mediated social interaction, have increasingly been replaced or supplemented by text-based, asynchronous, and platform mediated forms of exchange (Tarofder et al., 2023; Wang et al., 2015). Yet, although smartphones have facilitated communication and wide-spread access to information, accumulating evidence suggests that higher levels of engagement are associated with a range of adverse psychological and functional outcomes, including diminished quality of life, sleep disturbances, and increased symptoms of anxiety and depression (Leon Mendez et al., 2024; Li & Yang, 2024; Lu et al., 2024; Sohn et al., 2019). In response, the scientific discourse has shifted from early notions of “smartphone addiction” toward the more fine grained concept of problematic smartphone use (PSU), a behavioral pattern commonly conceptualized as maladaptive patterns marked by impaired control, persistence despite negative consequences, and functional impairment (Anbumalar & Binu Sahayam, 2024; Crowhurst & Hosseinzadeh, 2024; Montag et al., 2019) [anonymized for peer review]. Of note, within this research landscape, several other phenomena related to smartphone use received considerable attention, e.g. “nomophobia”, defined as the fear of being unable to access or use one’s smartphone (Ferreira et al., 2025) or the “fear of missing out” (FOMO), which reflects concerns about missing rewarding social experiences (Stirnberg et al., 2024; Zhang et al., 2023). These phenomena illustrate how smartphones may function simultaneously as sources of reassurance and as drivers of stress, reinforcing cognitive and affective cycles of addictive behavior (Brand et al., 2025) [anonymized for peer review].

Remarkably, these developments coexist with an apparently opposing trend that has received far less scientific attention. Telephone anxiety, also referred to as telephone phobia or “telephobia” (Kinchin, 1992), describes a marked fear of making or receiving phone calls (Babbitt & Parrish, 1991; Kinchin, 1992). (Bairwa et al., 2024). In clinical settings, fear of telephone communication is most commonly observed in the context of social anxiety disorder, where concerns about negative evaluation and social performance can generalize to voice only interactions (Gao et al., 2025). In this regard, telephone conversations are particularly challenging since they require real time social engagement while depriving individuals of visual cues that might otherwise facilitate emotion regulation and interpretation of social feedback (Novick, 2008; Zhang et al., 2025). Moreover, anticipatory concerns regarding verbal performance, potential misunderstandings, or an inability to respond appropriately are often accompanied by marked physiological arousal (Gonzalez-Bono et al., 2002; Thomas & Johnco, 2025). Such experiences may promote the avoidance of phone calls, which could subsequently foster anxiety via negative reinforcement, highlighting the relevance of identifying factors associated with the emergence and maintenance of such avoidance behavior.

Although long recognized in clinical practice and notwithstanding the use of the term “telephobia” since the 1990s, recent years have witnessed a pronounced increase in public and media attention to this behavior (Fischer, 2025; Rayasam, 2016; Russell, 2023; USwitch, 2024). Concurrently, systematic empirical research on telephone anxiety remains remarkably scarce, and it is thus far unclear which factors contribute to this phenomenon beyond a set of heterogeneous motives underlying public and media interest, which lie outside the scope of the present work. Instead, we raise the question whether telephone anxiety could be closely associated with maladaptive smartphone use behaviors, a notion supported by preliminary survey evidence indicating that anxious reactions to phone calls are relatively prevalent, particularly among younger cohorts who otherwise report high levels of digital media use (Conversation, 2024). At first glance, this may appear counterintuitive; however, current digital communication technologies offer numerous alternatives that facilitate avoidance, such as text messaging and chat-based applications, allowing individuals to fulfill social and practical demands without engaging in synchronous voice-based interaction. Identifying psychological and behavioral factors associated with such avoidance may therefore also be relevant for understanding potential risk and vulnerability patterns and, ultimately, for informing preventive approaches. Against this background, the present study sought to explore putative associations between telephone anxiety and multiple facets of smartphone-related behavior. Moreover, as this has not yet been addressed in the extant scientific literature, we examine how such associations relate to broader psychological characteristics, including personality traits, social anxiety, and other specific phobias, thereby characterizing factors that may be relevant to the development and prevention of more pronounced anxiety-related avoidance.

## 2. Materials and Methods

### 2.1 Participants

In an anonymized online survey using REDCap (https://project-redcap.org/; last access 02/02/2026) we recruited 256 participants between July and November 2025. The study was advertised via the working group’s website as well as local, national, and social media. After exclusion of participants aged < 18 or > 65 years and non-completed surveys, a full sample of n = 129 (male/female/diverse: 19/109/1) was considered for data analysis. Written informed consent was given by all participants prior to inclusion in our study. The Ethics Committee of the Medical Faculty at Heidelberg University, Germany approved the study, which was carried out in compliance with the Declaration of Helsinki. All participants had the option to enter their email address in a separate form (to maintain anonymity of the original data), to participate in a raffle for a voucher after completing the survey.

### 2.2 Procedure

The online survey comprised questionnaires regarding the following domains: demographics (age, sex, presence of co-morbid mental disorders), digital communication behavior (estimated use duration in hours per day, frequency of sending SMS/MMS per day [never, less than daily, once per day, more than once per day], frequency of using messenger apps per day [never, less than daily, once per day, more than once per day], the Smartphone Addiction Inventory [SPAI, recoded to SPAI-I total score and factors; (Lin et al., 2014; Pavia et al., 2016)]), depressiveness (Patient Health Questionnaire-9 [PHQ-9; (Kroenke et al., 2010)]), social phobia symptoms (as assessed by the Mini – social phobia inventory [Mini-SPIN; (Wiltink et al., 2017)], the Fear of Missing Out Scale [FoMOS; (Przybylski et al., 2013)], the Nomophobia Questionnaire [NMP-Q; (Rodriguez-Garcia et al., 2020)] and the Barratt Impulsiveness Scale (BIS; (Patton et al., 1995)). Personality dimensions were assessed using the 30-Item-Short-Version of the NEO Five Factor Inventory (NEO-FFI; (Körner et al., 2008)).

We used the Phobia Questionnaire [PHQ; (Marks & Mathews, 1979)], a self-report instrument designed to assess the severity of avoidance behavior across different phobia domains. The questionnaire comprises 15 items covering major DSM-related phobia categories, including agoraphobic, social, blood/injury-related, and specific situational fears, with higher scores reflecting greater avoidance and phobic symptom severity. Since to date, a specific psychometric instrument that reliably measures “telephobia” is lacking, we operationalized this condition using a two-step approach. First, based on an additive study-specific item on the PHQ indicating the magnitude of avoidance of making or receiving phone calls because of fear or other unpleasant feelings, we defined individuals with “telephobia” based on ratings of 4 (“definitely avoid it”) or higher. Second, in participants scoring ≥ 4 on the PHQ item, the APA Severity Measure for Specific Phobia – Adult (APA-SMSP; (Craske et al., 2013) was administered to assess the severity and functional impact of specific phobia symptoms over the past seven days.

### 2.3 Data analysis

We followed multiple analytical approaches in this study. First, we defined subgroups of individuals with and without telephone anxiety based on the extent of their avoidant behavior in the context of making or receiving phone calls. This distinction was defined by introducing an additional study-specific item of the PHQ, assessing avoidance of initiating or answering phone calls (PHQ+). Participants scoring ≥ 4 (“Definitely avoid it”) on this item were assigned to a “telephobic” (Phob; *n* = 70; male/female/diverse: 9/60/1), whereas participants scoring below 3 were classified as non-telephobic (nonPhob; *n* = 59; male/female/diverse: 10/49/0). Subsequently, we investigated subgroup differences across all demographic and psychometric domains described above. Next, for those variables that indicated a significant between-group effect, we explored associations between these factors and the magnitude of telephone avoidance (PHQ+) as well as the overall phobia severity, as reflected by the APA-SMSP scores. Eventually, we complemented these analyses using a mediation approach.

#### 2.3.1 Between-group differences

Before calculating scores and sub-factors of the questionnaires, median imputation was used to fill in missing values of single items for nonPhob and Phob separately. Subsequently, descriptive statistics (mean, SD, min-max) in the respective samples (full sample n = 129, nonPhob n = 59, and Phob n = 70) and statistical tests between nonPhob and Phob (comprising two-samples t-tests [two-samples Wilcoxon tests in case of non-normal data] and χ² tests) and effect sizes (Cohen’s d [Cohen’s w in case of χ² tests]) were calculated in R (version 4.5.1; https://www.r-project.org/; last access 02/03/2026) implemented in RStudio (version 2025.09.1; https://posit.co/download/rstudio-desktop/; last access 02/03/2026; see table 1 for further details).

**Table 1.** Demographics and psychometric scores.

|  | Full sample n = 129 (mean) | SD | Min-Max | nonPhob n = 59 (mean) | SD | Min-Max | Phob n = 70 (mean) | SD | Min-Max | Statistic (df) | p<sub>nonPhob vs Phob</sub> | Effect size (Cohen's d) |
|---|---|---|---|---|---|---|---|---|---|---|---|---|
| Age | 35.24 | 12.43 | 18-65 | 37.29 | 12.55 | 19-65 | 33.51 | 12.15 | 18-65 | 2453.5<sup>a</sup> | 0.07 | 0.31 |
| Sex (m/f/d) | 19/109/1 | - | - | 10/49/0 | - | - | 9/60/1 | - | - | 1.23 (2)<sup>b</sup> | 0.54 | 0.10<sup>c</sup> |
| Co-morbid mental disorder [n] | 58 | - | - | 22 | - | - | 36 | - | - | 2.59 (1)<sup>b</sup> | 0.11 | 0.14<sup>c</sup> |
| Estimated use duration [h] | 4.26 | 2.09 | 1-12 | 3.67 | 1.66 | 1-8 | 4.75 | 2.30 | 1-12 | 1495<sup>a</sup> | **0.007** | 0.53 |
| Sending SMS/MMS | 0.82 | 0.96 | 0-3 | 0.81 | 0.92 | 0-3 | 0.82 | 0.99 | 0-3 | 2096<sup>a</sup> | 0.88 | 0.02 |
| Using messenger-apps | 2.84 | 0.49 | 0-3 | 2.90 | 0.36 | 1-3 | 2.80 | 0.58 | 0-3 | 2161.5<sup>a</sup> | 0.40 | 0.20 |
| SPAI-I total score | 46.72 | 12.46 | 26-83 | 42.56 | 10.21 | 26-70 | 50.23 | 13.16 | 27-83 | -3.73 (126.18)<sup>d</sup> | ***< 0.001*** | 0.64 |
| SPAI-I time spent | 10.02 | 2.84 | 4-16 | 9.15 | 2.72 | 4-16 | 10.74 | 2.75 | 4-16 | -3.28 (127)<sup>d</sup> | ***0.001*** | 0.58 |
| SPAI-I compulsivity | 6.39 | 2.18 | 4-13 | 5.71 | 1.69 | 4-10 | 6.96 | 2.38 | 4-13 | 1434.5<sup>a</sup> | **0.003** | 0.59 |
| SPAI-I daily life interference | 13.51 | 4.24 | 8-27 | 12.44 | 3.24 | 8-24 | 14.41 | 4.76 | 8-27 | 1618.5<sup>a</sup> | 0.034 | 0.48 |
| SPAI-I craving | 11.40 | 3.74 | 5-20 | 10.44 | 3.40 | 5-18 | 12.21 | 3.84 | 5-20 | -2.75 (127)<sup>d</sup> | **0.007** | 0.49 |
| SPAI-I sleep interference | 5.40 | 2.39 | 3-12 | 4.81 | 2.11 | 3-10 | 5.90 | 2.51 | 3-12 | 1491<sup>a</sup> | **0.006** | 0.47 |
| PHQ-9 total score | 8.33 | 5.86 | 0-25 | 6.19 | 4.68 | 0-23 | 10.14 | 6.16 | 0-25 | 1265.5<sup>a</sup> | ***< 0.001*** | 0.71 |
| Mini-SPIN total score | 6.50 | 3.09 | 0-12 | 5.31 | 2.90 | 0-11 | 7.51 | 2.90 | 0-12 | 1230<sup>a</sup> | ***< 0.001*** | 0.76 |
| FoMOS total score | 26.02 | 7.60 | 10-50 | 24.89 | 6.64 | 11-40 | 26.96 | 8.25 | 10-50 | -1.54 (127)<sup>d</sup> | 0.13 | 0.27 |
| BIS total score | 61.22 | 10.06 | 40-92 | 59.14 | 10.89 | 40-91 | 62.97 | 9.00 | 42-92 | 1512<sup>a</sup> | **0.009** | 0.39 |
| BIS attentional | 17.91 | 3.90 | 10-28 | 16.69 | 3.90 | 10-26 | 18.93 | 3.63 | 10-28 | -3.37 (127)<sup>d</sup> | ***0.001*** | 0.59 |
| BIS motor | 20.40 | 3.39 | 11-32 | 20.08 | 3.58 | 11-30 | 20.66 | 3.22 | 15-32 | 1863.5<sup>a</sup> | 0.34 | 0.17 |
| BIS nonplanning | 22.91 | 4.96 | 12-37 | 22.36 | 5.12 | 12-37 | 23.39 | 4.81 | 13-36 | 1756<sup>a</sup> | 0.14 | 0.21 |
| NEO-FFI neuroticism | 13.62 | 5.48 | 0-24 | 11.25 | 4.96 | 0-23 | 15.61 | 5.13 | 3-24 | 1089<sup>a</sup> | ***< 0.001*** | 0.86 |
| NEO-FFI extraversion | 11.57 | 3.53 | 2-20 | 13.14 | 3.32 | 5-20 | 10.24 | 3.16 | 2-17 | -5.06 (127)<sup>d</sup> | ***< 0.001*** | 0.89 |
| NEO-FFI openness | 13.79 | 4.84 | 3-24 | 13.49 | 4.75 | 3-23 | 14.04 | 4.94 | 4-24 | -0.64 (127)<sup>d</sup> | 0.52 | 0.11 |
| NEO-FFI agreeableness | 17.65 | 4.11 | 7-24 | 17.90 | 3.84 | 8-24 | 17.44 | 4.34 | 7-24 | 2166<sup>a</sup> | 0.63 | 0.11 |
| NEO-FFI conscientiousness | 17.52 | 4.25 | 6-24 | 17.92 | 3.83 | 7-24 | 17.19 | 4.57 | 6-24 | 2264.5<sup>a</sup> | 0.35 | 0.17 |
| NMP-Q total score | 67.51 | 25.03 | 20-140 | 58.56 | 22.95 | 20-107 | 75.06 | 24.35 | 23-140 | -3.94 (127)<sup>d</sup> | ***< 0.001*** | 0.70 |
| PHQ total score | 37.69 | 20.43 | 4-99 | 26.61 | 15.33 | 5-77 | 47.03 | 19.58 | 4-99 | 809.5<sup>a</sup> | ***< 0.001*** | 1.15 |
| PHQ agoraphobia | 10.88 | 8.32 | 0-37 | 7.81 | 7.12 | 0-32 | 13.46 | 8.44 | 0-37 | 1201<sup>a</sup> | ***< 0.001*** | 0.72 |
| PHQ blood-injury phobia | 9.26 | 7.96 | 0-33 | 6.02 | 6.20 | 0-31 | 12.00 | 8.28 | 0-33 | 1091<sup>a</sup> | ***< 0.001*** | 0.81 |
| PHQ social phobia | 17.55 | 8.73 | 0-37 | 12.78 | 6.69 | 0-31 | 21.57 | 8.24 | 2-37 | 811<sup>a</sup> | ***< 0.001*** | 1.16 |
| PHQ+ making phone calls | 3.93 | 2.56 | 0-8 | 1.53 | 1.18 | 0-3 | 5.96 | 1.36 | 4-8 | 0<sup>a</sup> | ***< 0.001*** | 3.47 |
| APA-SMSP average total score | - | - | - | - | - | - | 1.46 | 0.94 | 0-3.6 | - | - | - |

*Abbreviations:* SD - standard deviation, Min - minimum value, Max - maximum value; m - male, f - female, d - diverse; SPAI-I - SPAI five-factor model, SAS-SV - short version of the Smartphone Addiction Scale, PHQ-9 - Patient health Questionnaire-9, Mini-SPIN - Mini-Social Phobia Inventory, FoMOS - Fear of Missing Out Scale, BIS - Barratt Impulsiveness Scale, NEO-FFI - NEO-Five Factor Inventory, NMP-Q - Nomophobia Questionnaire, PHQ - Phobia Questionnaire, PHQ+ making phone calls - Additional question in style of the PHQ about making phone calls, APA-SMSP - Severity Measure for Specific Phobia - Adult. <sup>a</sup> Wilcoxon W, <sup>b</sup> χ², <sup>c</sup> Cohen's w, <sup>d</sup> t-value . Significant results surviving FDR-correction in bold font, significant results surviving Bonferroni-correction in italic font. Note: Life-time co-morbid mental disorders were alcohol-use (Phob n = 2) and other drug use disorders (NonPhob n = 1, Phob n = 1), depression (NonPhob n = 16, Phob n = 30), anxiety disorder (NonPhob n = 11, Phob n = 26), trauma-related disorders (NonPhob n = 3, Phob n = 7), other (NonPhob n = 3, Phob n = 8, i.e. ADHD n = 5, eating disorder n = 3, personality disorder n = 2, autism n = 1, somatoform disorder n = 1).

#### 2.3.2 Correlation analyses

Spearman correlations were calculated in Phob (n = 70) for parameters showing significant differences between nonPhob and Phob (see table 1 and figure 1 for further details).

**Figure 1.**
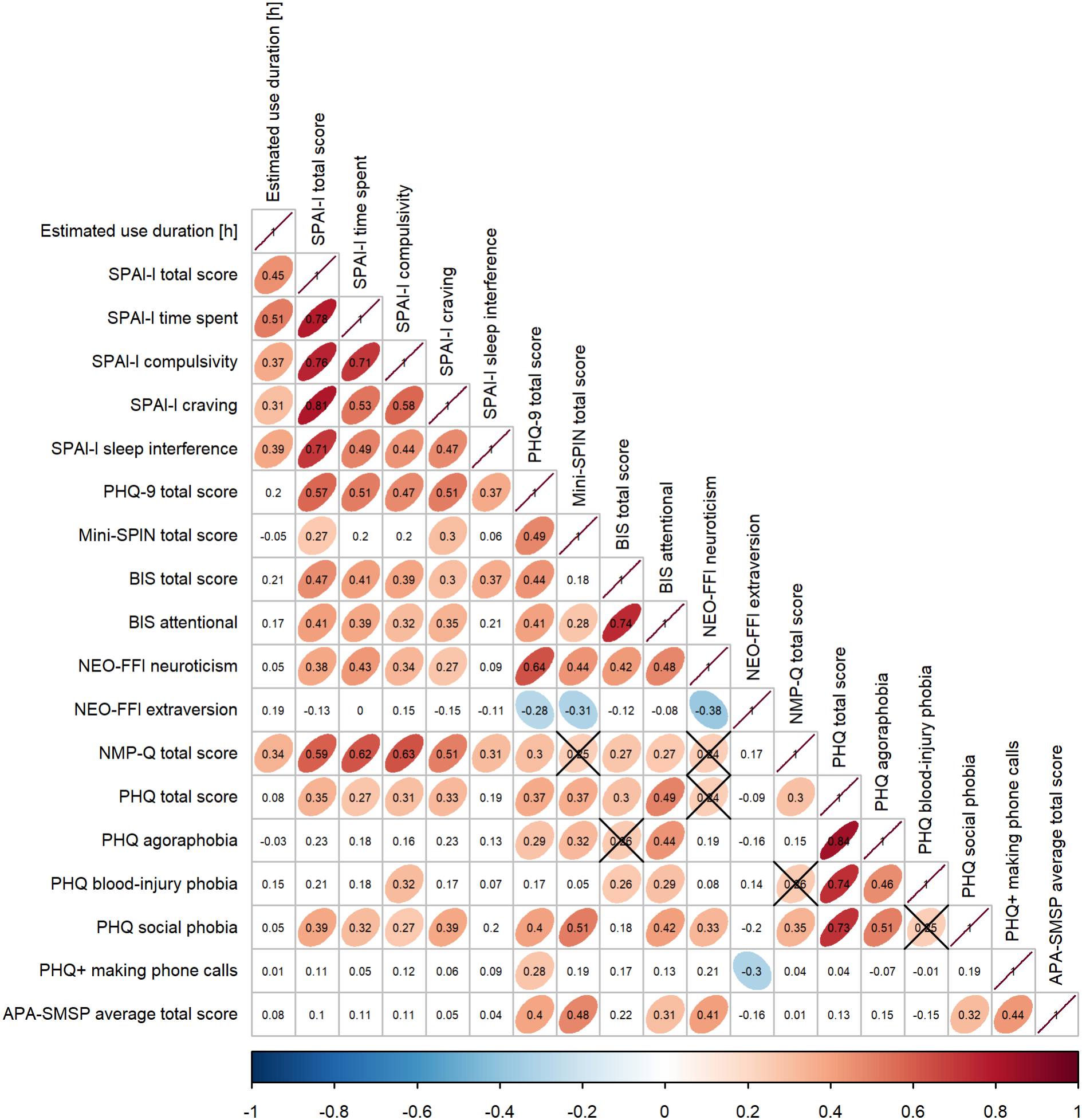
Spearman correlations between using behavior and psychometric data. Positive correlations (p < 0.05) are displayed as red ellipses, negative correlations as blue ellipses. Crossed-out cells indicate correlations not surviving FDR-correction. Numbers show ρ-values. This figure was created using R and GIMP.

#### 2.3.3 Mediation analysis

To exploratively test for associations between smartphone use behavior and phone avoidance via personality in Phob (n = 70), mediation analyses (two models) with 10000 bootstrap samples (using the mediation package in R) were performed using NEO-FFI neuroticism as mediator for association between SPAI-I total score and PHQ+ / APA-SMSP score.

## 3. Results

### 3.1 Between-group differences

Significant differences between nonPhob and Phob were found for several smartphone-use parameters, such as estimated use duration in hours (p = 0.007), SPAI-I total score (p < 0.001), SPAI-I time spent (p = 0.001), SPAI-I compulsivity (p = 0.003), SPAI-I craving (p = 0.007) and SPAI-I sleep interference (p = 0.006). The groups also significantly differ in terms of depressiveness (PHQ-9 total score, p < 0.001), social phobia symptoms (Mini-SPIN total score, p < 0.001), and further specific phobia symptoms (all PHQ factors p<0.001). Further significant differences between the groups were detected with respect to impulsiveness (BIS total score p = 0.009; BIS attentional subscore p = 0.001) and personality traits, i.e. neuroticism (p < 0.001) and extraversion (p < 0.001; see table 1 for further details).

### 3.2 Correlation analyses

Spearman correlations within Phob (n = 70) revealed significant, FDR-corrected associations between phone call avoidance (PHQ+) and depressiveness (PHQ-9, positive association) and extraversion (negative association). Further significant associations were detected between PHQ+/ APA-SMSP and depressiveness (PHQ-9), social anxiety (Mini-SPIN and PHQ social phobia subscale), attentional impulsivity (BIS) and neuroticism (all positive associations), see correlation matrix depicted in figure 1 for details.

Apart from these relationships, the correlation matrix revealed FDR-significant associations between smartphone use behavior, depressiveness, phobia, impulsiveness, and distinct personality dimensions, particularly neuroticism and extraversion. Of note, we detected positive correlations between smartphone use using behavior and social anxiety but non-significant associations between smartphone use behavior and telephone anxiety (PHQ+/APA-SMSP score). Further noteworthy associations were relationships between neuroticism and smartphone use behavior, especially when considering the positive correlation between neuroticism and PHQ+/APA-SMSP scores. This pattern suggested an indirect link between smartphone use behavior and PHQ+/APA-SMSP via neuroticism, which we subsequently tested using mediation analysis.

### 3.3 Mediation analysis

Within Phob (n = 70) mediation Analysis using NEO-FFI neuroticism scores as mediator between SPAI-I total scores and APA-SMSP average total score revealed indirect-only mediation (ACME: estimate = 0.012, p = 0.002; ADE: estimate = -0.004, p = 0.657; Total effect: estimate = 0.009, p = 0.308; Proportion mediated: estimate = 141.41 %, p = 0.3092), confirming the hypothesized model that using behavior (in terms of SPAI-I total score) has an effect on the severity of phone call avoidance behavior regarding being on the phone (in terms of APA-SMSP average total score) via neuroticism (in terms of NEO-FFI neuroticism scores); see figure 2.

**Figure 2.**
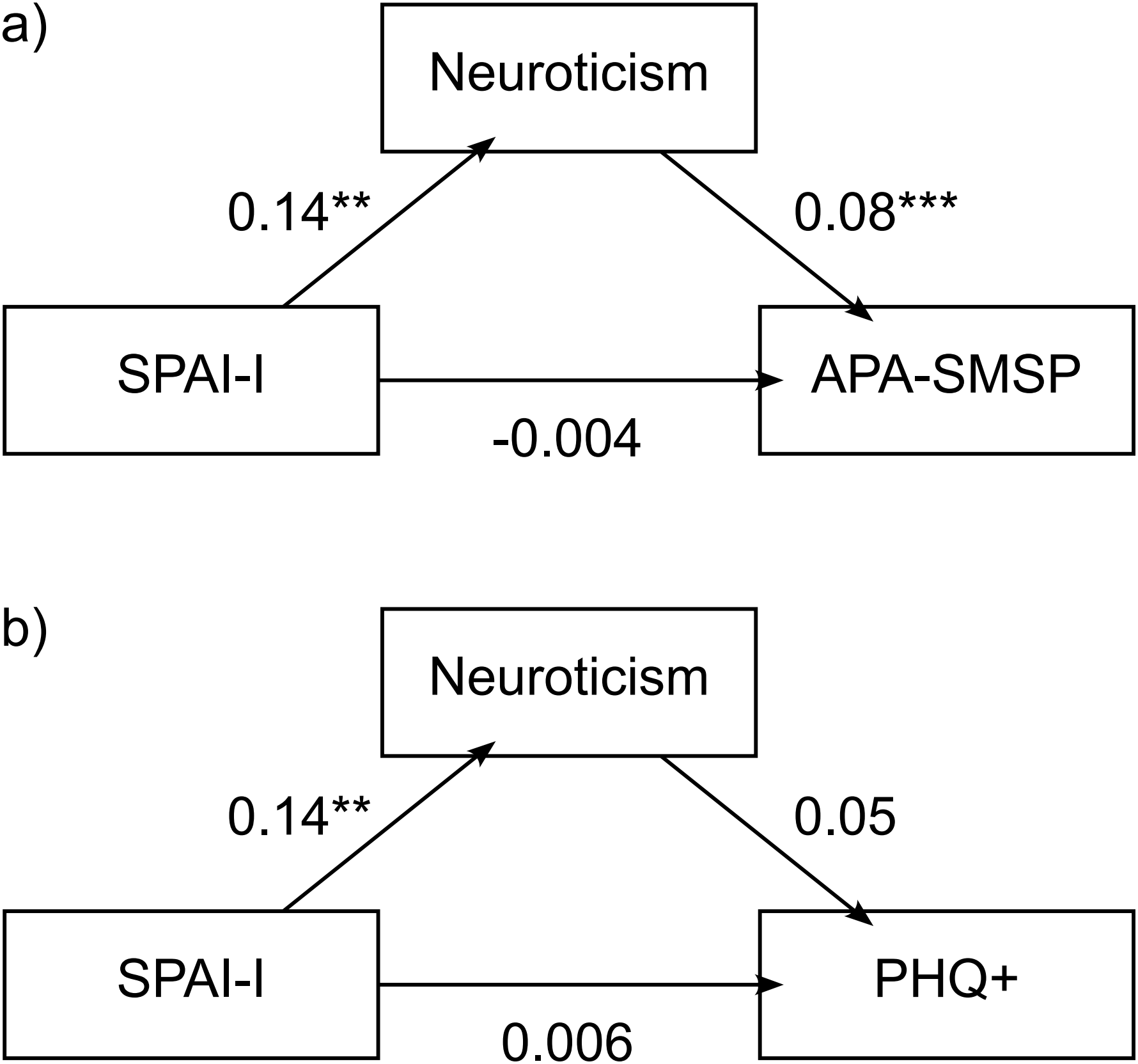
Path models of the mediation analyses. a) Mediation Analysis using NEO-FFI neuroticism scores as mediator between SPAI-I total scores and APA-SMSP average total score (indirect-only mediation). b) Mediation Analysis using NEO-FFI neuroticism scores as mediator between SPAI-I total scores and PHQ+ (non mediation). Numbers along paths show linear model estimates/coefficients of the respective path. ** p < 0.01, *** p < 0.001.

A similar model using PHQ+ making phone calls as dependent variable showed no significant effect of the linear model combining SPAI-I total and NEO-FFI neuroticism to explain PHQ+ making phone calls (F-statistic: 1.973 on 2 and 67 degrees of freedom, p = 0.147). Therefore, no evidence was given that the independent variable and the mediator combined (paths SPAI-I total score → PHQ+ making phone calls and NEO-FFI neuroticism → PHQ+ making phone calls) significantly account for the dependent variable and the analysis was terminated.

## 4. Discussion

In this study, we examined the relationship between telephone anxiety, smartphone-related behaviors, and broader psychological characteristics. Three main findings emerged. First, individuals with pronounced telephone avoidance showed higher levels of smartphone use together with elevated levels of anxiety, depression and distinct personality traits. Second, within the telephobic subgroup, the severity of telephone anxiety was primarily associated with depressive symptoms, social anxiety, and personality traits, rather than with smartphone use per se. Third, mediation analyses suggested an indirect link between smartphone use and telephone anxiety severity via neuroticism, pointing to personality-related vulnerability underlying this association.

The first main finding suggests that individuals with pronounced telephone avoidance also exhibit higher levels of smartphone use alongside elevated social anxiety, phobic and depressive symptoms. Further, the subgroups also significantly differed in terms of distinct personality traits. This pattern is broadly consistent with existing evidence linking elevated smartphone engagement to increased psychological distress, including anxiety and depression (J. et al., 2023; Lu et al., 2024; Matar Boumosleh & Jaalouk, 2017; Sohn et al., 2019), although such associations are known to vary across populations and contexts (Brand et al., 2025; Brand et al., 2019) [anonymized for peer review]. Importantly, the higher smartphone use observed in the telephobic group is unlikely to reflect mere frequency of use, but rather a more problematic pattern characterized by impaired control and functional interference, as captured by the SPAI-I (Pavia et al., 2016). The co-occurrence of telephone anxiety with elevated anxiety and depressive symptoms further suggests that telephone avoidance is embedded within a broader psychopathological context rather than representing an isolated phenomenon (Bairwa et al., 2024). Previous research has consistently demonstrated that PSU is more prevalent among individuals reporting higher internalizing symptoms (Mancinelli et al., 2022; Marin-Dragu et al., 2023), raising the possibility that smartphone use serves emotion regulation functions in the presence of negative affect (Arato et al., 2023; Li et al., 2020; Yin et al., 2024). Over time, reliance on digitally mediated communication could potentially reinforce avoidance patterns and contribute to the persistence of both psychological distress and maladaptive smartphone use (Yetim et al., 2025). In this regard, the observed differences in personality traits provide additional context for this association. Higher neuroticism and lower extraversion have been repeatedly associated with both anxiety-related behaviors and PSU (Kotov et al., 2010; Paulus et al., 2016; Regzedmaa et al., 2023; Wei et al., 2023), and such traits may predispose individuals to perceive direct, synchronous communication as particularly demanding while favoring asynchronous, controllable forms of interaction afforded by smartphones.

Yet, interestingly, despite the clear-cut between-group differences that emerged in terms of smartphone use behavior, within the telephobic subgroup, the severity of telephone anxiety was not significantly related to the magnitude of smartphone use. This dissociation suggests that PSU characterizes telephone avoidance at the group level but is not directly related to its severity, which appears more strongly determined by affective symptoms and personality traits. This finding aligns with clinical models of anxiety that emphasize the central role of internalizing symptoms and stable personality traits in shaping symptom severity (Janczak & Soroko, 2025; Stein et al., 2021). Depressiveness and social anxiety are well-established correlates of avoidance behaviors (Knowles & Olatunji, 2020), particularly in contexts that involve social evaluation, performance pressure, and uncertainty (Hur et al., 2020). Direct phone communication combines several of these features, requiring real-time verbal interaction while limiting access to visual and contextual cues (Humphrey et al., 2025), which could foster concerns about negative evaluation and loss of control (Kelly-Turner & Radomsky, 2022). Within this framework, higher levels of telephone anxiety could reflect a generalization of social-evaluative fears rather than specific digital media habits. The associations with personality traits seem to support this view, since neuroticism is consistently linked to heightened emotional reactivity, threat sensitivity, and maladaptive coping, all of which are central to anxiety maintenance (Cisler et al., 2010; Clauss et al., 2020). On the other hand, lower extraversion is associated with reduced approach motivation and lower perceived reward from direct social interaction (Duffy et al., 2018), potentially increasing the subjective burden of voice-based communication.

Nevertheless, the findings of this study provide preliminary evidence for a putative link between smartphone use and telephone anxiety by identifying neuroticism as a key intermediary factor. The mediation analysis demonstrated an indirect-only effect, indicating that PSU was associated with greater severity of telephone anxiety exclusively via higher levels of neuroticism. This pattern suggests that personality-related vulnerability may represent an important pathway linking these phenomena, being in line with previous research showing that stress-related increases in smartphone use behavior are mediated by individual personality differences, neuroticism and extraversion (Cho et al., 2017). Such an indirect association is compatible with different, not mutually exclusive interpretations. Neuroticism reflects a stable disposition toward heightened emotional reactivity and stress sensitivity (Widiger & Oltmanns, 2017), which may predispose vulnerable individuals to perceive telephone communication as potentially threatening (Kaplan et al., 2015), while increased smartphone use (in terms of non-calling functions) may serve as a compensatory strategy to reduce uncertainty and distress. Conversely, sustained exposure to smartphone-mediated environments characterized by social determinants (Sun et al., 2023) [anonymized for peer review] and constant availability may further intensify neurotic traits, thereby indirectly increasing the risk for anxious and avoidant behavior (Mansuroglu & Smith, 2026). Eventually, a reciprocal process is also conceivable, whereby pre-existing affective vulnerability contributes to both problematic smartphone use and increased anxiety in direct interpersonal communication.

We acknowledge several potential limitations of the present study. The sample size was relatively modest compared to large-scale survey studies; however, the comprehensive psychometric assessment enabled an in-depth examination of multiple key variables that are often not included in large-scale studies due to the time constraints associated with extensive assessments. The cross-sectional design precludes causal conclusions, yet our findings emphasize the relevance of personality traits in understanding the relationship between smartphone use and telephone anxiety and underscore the need for longitudinal research to clarify directionality and underlying mechanisms. Further, the broad age range of the sample may have further attenuated the detection of direct associations between smartphone use and telephone avoidance, potentially particularly affecting younger age groups that frequently exhibit PSU behavior(J. et al., 2023; Lu et al., 2024; Sohn et al., 2019). A further limitation is the pronounced sex imbalance of the sample, with approximately 84% female participants, which limits the generalizability of the findings. As PSU, stress-(Li et al., 2020; Maxwell et al., 2025; Sobieska et al., 2025) and anxiety-related symptoms may differ between men and women, the present results may primarily reflect patterns characteristic of women. Future research should therefore include more balanced samples and specifically examine potential sex-related effects.

Another limitation concerns the operationalization of telephone anxiety using an additional study-specific PHQ item assessing avoidance of making or receiving phone calls because of fear or other unpleasant feelings. Although this item was embedded within the PHQ framework and therefore specifically targeted fear-related avoidance rather than mere communication preference, it has not yet been formally validated with respect to distinct psychometric criteria. Moreover, no standardized clinical interviews were conducted; therefore, “telephobia,” as operationalized in the present study by telephone avoidance due to fear and related distress, should not be equated with a formally established clinical diagnosis. Eventually, the present design did not allow us to account for additional factors such as professional (Bairwa et al., 2024) or cultural background (Mansuroglu & Smith, 2026), which may meaningfully shape both communication behavior and telephone-related distress. Future studies specifically designed to address these variables are warranted, especially given the paucity of empirical research on telephone anxiety despite increasing societal and media attention to this phenomenon.

Keeping these limitations in mind, the present study suggests a close relationship between PSU and telephone anxiety, yet the absence of a direct association between the two challenges simplistic causal accounts in which increased digital communication is assumed to directly intensify telephone-related fear. Rather, the findings point toward a model in which smartphone use may act as a contextual or facilitating factor at the group level, whereas the magnitude of telephone anxiety is more strongly determined by affective symptom burden and personality structure. By identifying psychological and behavioral factors associated with telephone anxiety, these findings may contribute to a better understanding of relevant risk and vulnerability patterns and inform the development of preventive approaches. In particular, they suggest that prevention focused on communication habits or smartphone use alone may be insufficient, and may benefit from also considering underlying depressive symptoms, social anxiety, and trait-like vulnerabilities.

## Data Availability

The data that support the findings of this study are available from the authors upon reasonable request.

## Ethical approval

The Ethics Committee of the Medical Faculty at Heidelberg University, Germany approved the study (EC no. S-045/2021. All procedures performed in studies involving human participants were in accordance with the ethical standards of the institutional and/or national research committee and with the 1964 Helsinki declaration and its later amendments or comparable ethical standards.

This article does not contain any studies with animals performed by any of the authors

## Informed consent

Informed consent was obtained from all individual participants included in the study.

## Consent to publish

All participants have agreed for their anonymized data to be published.

## Author contributions (CRediT)

NDW: Conceptualization, methodology, validation, investigation, writing (original draft, review & editing), supervision, project administration. MMS: Methodology, software, formal analysis, investigation, data curation, writing (original draft, review & editing), visualization, project administration. RCW: Conceptualization, methodology, validation, formal analysis, investigation, resources, data curation, writing (original draft, review & editing), visualization, supervision, project administration.

